# Early retinal and choroidal blood flow decline precedes microvascular dropout and is associated with vision loss after ^125^I-plaque brachytherapy

**DOI:** 10.64898/2026.11.30.26369309

**Authors:** Michelle R. Tamplin, Jui-Kai Wang, Fangfang Jiang, Gideon K. D. Zamba, Noriyoshi Takahashi, Yun Jae Choi, H. Culver Boldt, Elaine M. Binkley, Isabella M. Grumbach, Randy H. Kardon

## Abstract

**Purpose:** To characterize the time course of ocular blood flow, retinal structure, microvasculature and visual function after ^125^I-plaque brachytherapy for uveal melanoma, and to test whether early change predicts vision loss.

**Methods:** Thirteen patients were imaged before treatment and followed for a mean of 33 months with laser speckle flowgraphy (LSFG), optical coherence tomography (OCT), OCT angiography (OCTA) and logMAR acuity in both eyes, and 10-2 perimetry in the treated eye. Change in global indices was modeled with piecewise mixed-effects models divided at 7 months. Early slopes were correlated with change in acuity and mean deviation (MD) at 24 months.

**Results:** In treated eyes, all LSFG indices declined steeply over the first 7 months (mean blur rate, MBR, −1.9% per month, p < 0.001), then three- to fourfold more slowly. Ganglion cell plus inner plexiform layer (GC-IPL) thickness declined steadily (−0.68% per month early, −0.56% late; both p < 0.001. OCTA skeleton density, acuity and MD changed significantly only after 7 months. On a standardized scale, early LSFG slopes were largest. Fellow eyes were largely stable. Steeper early decline in P90 MBR (top-decile flow; ρ = −0.66, p = 0.028) and whole-image MBR (ρ = −0.61, p = 0.045) was associated with greater acuity loss at 24 months, unlike OCT or OCTA measures.

**Conclusions:** Global LSFG indices show the largest early change, and early flow decline is associated with later vision loss. Regional analyses are needed to detect early focal injury, such as in the parafovea.

## INTRODUCTION

Radiation retinopathy is a frequent and progressive complication of ^125^I-plaque brachytherapy for uveal melanoma and a leading cause of vision loss after treatment.^1–5^ Vision loss typically develops 2 to 5 years after radiotherapy,^2,3,6^ and the first clinical signs on fundus photography (intraretinal hemorrhages, microaneurysms, telangiectatic or sclerotic vessels, cotton wool spots) usually appear between 1 and 2 years.^7–9^ OCT angiography (OCTA) has detected capillary loss in eyes without clinical maculopathy and progressive dropout as early as 6 to 12 months after treatment,^10–14^ and hyperreflective foci on OCT, thought to reflect microglial activation, can precede radiation macular edema.^15,16^ However, no imaging measure has yet been validated as an early biomarker of radiation retinopathy.^17^ The interval between radiation exposure and clinical detection therefore remains poorly characterized, and it is during this interval that protective treatment is most likely to succeed.

Animal studies show that superficial microvascular beds lose blood flow within hours to days of irradiation,^18–20^ suggesting that blood flow may change before structural damage becomes visible. In a cross-sectional study, we found reduced retinal and choroidal blood flow by laser speckle flowgraphy (LSFG) in treated compared with fellow eyes, including in 5 of 6 patients imaged within 6 months of brachytherapy.^21^ LSFG has also been used to study glaucoma,^22^ ischemic optic neuropathy^23^ and systemic hypertension.^24^ Whether flow declines before, with, or after neuronal loss and capillary dropout within the same eyes has not been established, nor whether the rate of early flow decline predicts visual outcome.

We therefore followed 13 patients prospectively from before treatment with LSFG, OCT, OCTA, visual acuity and perimetry. Here we report the population time course of each modality using global indices, meaning single summary values per scan or test, each analyzed with a piecewise linear mixed-effects model that separates an early (0 to 7 months) from a late (beyond 7 months) period. Our aims were to determine which measures change significantly in the early period, whether early change differs in rate from later change, and whether early change predicts later vision loss.

Global indices are a natural first step because they are reproducible and available for every visit, but they average over the whole scan and can dilute focal injury, a limitation considered in the Discussion.

## METHODS

### Study participants

Both eyes of 13 patients with uveal melanoma treated with ^125^I-plaque brachytherapy in one eye were studied. Patients were consecutively enrolled from the Ocular Oncology Clinic at the University of Iowa Hospitals and Clinics before treatment. All participants gave written informed consent. The study adhered to the tenets of the Declaration of Helsinki and was approved by the University of Iowa Institutional Review Board. Patients were imaged once before radiotherapy and at multiple visits during follow-up (Table 1). LSFG, OCT and OCTA were acquired at each visit and 10-2 perimetry at least every 6 to 12 months. Time was measured in months from the radiation treatment date; the pre-treatment baseline visit was assigned time 0. Blood pressure (Dinamap Pro Series 100V2, GE Medical Systems) and intraocular pressure (Tono-Pen XL, Reichert) were measured before LSFG to calculate mean ocular perfusion pressure in the sitting position as two-thirds of mean arterial pressure minus intraocular pressure. Pupils were dilated with 1% tropicamide and 2.5% phenylephrine.

**Table 1.** Patient characteristics.

| **Features** | **Values** |
|---|---|
| Age, years (±SD) [range] | 57 (±10.3) [34-70] |
| Race, Caucasian (%) | 13 (100) |
| Sex, female (%) | 6 (46) |
| Hypertension (%) | 7 (54) |
| Diabetes mellitus (%) | 0 (0) |
| Laterality, right (%) | 7 (54) |
| Number of study visits, (±SD) [range] | 7 (±2.4) [3-11] |
| Follow-up time, months (±SD) [range] | 33 (±14.8) [6-51] |

### Visual acuity and perimetry

Best-corrected ETDRS visual acuity was measured at each visit and converted to logMAR.^25^ A change of 0.2 logMAR (2 lines) was taken as the minimal clinically important change.^26^ SITA Standard 10-2 perimetry (Humphrey Field Analyzer 750i, Carl Zeiss Meditec) was performed in the treated eye only, because the instrument compares each test with an age-matched normative database. Fields with fewer than 20% fixation losses, fewer than 33% false positives and false negatives were considered reliable; all fields met this criterion. Mean deviation (MD) was used as the global index.

### Laser speckle flowgraphy

Three successive LSFG scans (LSFG-NAVI, Softcare) of the optic nerve head and adjacent retina were acquired in both eyes at each visit. Blood flow at each pixel is expressed as mean blur rate (MBR, arbitrary units), which is linearly proportional to blood flow.^27–30^ Each measurement averages 118 frames over about 4 seconds (approximately four cardiac cycles) into a composite color-coded flow map. For longitudinal analysis, each composite image was registered to that patient’s baseline image by manually placed feature points and a homography transform, and only the area common to all visits was analyzed. Superpixel segmentation defined on the baseline image was applied to all later images.^21,31^ Five global indices were derived: the percentage of superpixels in the image with low flow (MBR < 5 AU; primarily choroidal blood flow) and high flow (MBR ≥ 20 AU; primarily inner retinal blood flow from arteriolar branches of the central retinal artery); the mean MBR of the lowest 10% (P_10_MBR) and highest 10% (P_90_MBR) flow value of superpixels; and the whole-image mean MBR. P_10_MBR predominantly reflects tissue (choroidal) flow and P_90_MBR predominantly reflects flow in the larger retinal vessels. The LSFG field covers the optic nerve head and adjacent retina, mostly nasal to the fovea, and therefore overlaps only partly with the macular OCT and OCTA scans.

### OCT and OCTA

A 6 × 6 mm OCTA scan centered on the foveal avascular zone (400 × 400 × 640 voxels) was acquired in both eyes at each visit (Optovue Avanti XR). The paired OCT volumes were segmented with a customized 3D graph-based algorithm to delineate the inner limiting membrane, the ganglion cell plus inner plexiform layer (GC-IPL), and the outer boundary of the retinal pigment epithelium complex.^32,33^ GC-IPL thickness and total retinal thickness were averaged within a fovea-centered elliptical annulus of standard Cirrus dimensions (vertical radii 0.5 and 2.0 mm, horizontal radii 0.6 and 2.4 mm). In one treated eye, segmentation failed at the final visit due to extensive macula edema and those thickness values were censored. OCTA images were registered to baseline (AKAZE features, RANSAC outlier rejection, homography), enhanced with a Hessian filter, binarized and skeletonized; vessel skeleton density was the proportion of skeleton pixels within the area common to all visits.^34–39^

### Dosimetry and clinical grading

Average radiation dose to the imaged macula and optic nerve head was calculated with PlaqueSimulator (v6.6, Eye Physics) from 81 points on a 3 × 3 grid over each region, as previously reported.^12,40^ Radiation retinopathy was diagnosed by a masked retina specialist (EMB) from color fundus photographs as the presence of any intraretinal hemorrhage, microaneurysm, sclerotic or telangiectatic vessel, cotton wool spot or hard exudate within the macula.^12^

### Statistical analysis

For each eye and outcome, change from baseline was calculated as Δ_iet_ = Y_iet_ − Y_ie0_, where *Y_iet_* is the value for patient *i* and eye *e* at *t* months after treatment and *Y_ie_*_0_ is the baseline (pre-treatment) value. The baseline visit (Δ = 0) was retained in the models. Change was analyzed in native units for all outcomes. Because the superpixel indices and OCTA skeleton density are themselves percentages, their change was expressed in percentage points, the absolute difference from the baseline percentage (a rise from 20% to 22% is 2 percentage points, whereas the percent change is 10%). For MBR (P10, P90, and mean) and OCT thickness, change was additionally expressed as percent change from baseline, 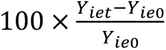. Percent change was not used for logMAR or MD, because both are logarithmic quantities whose baseline values can be near zero or negative, which makes percent change unstable.

Each outcome was analyzed with a piecewise linear mixed-effects model^41^ with a single division at 7 months: Δ_iet_ = β_0_ + β_1_t_pre_ + β_2_t_post_ + β_3_I(e = T) + β_4_t_pre_I(e = T) + β_5_t_post_I(e = T) + b_0,i_ + b_1,i_t + b_0,ie_ + b_1,ie_t + ε_iet_ where t_pre_ = min(t, 7), t_post_ = max(t − 7, 0), and I(e = T) indicates the treated eye. The patient-level random effects (*b*_0,*i*_, *b*_1,*i*_) and the eye-within-patient random effects (*b*_0,*ie*_, *b*_1,*ie*_) were assumed to follow bivariate normal distributions with unstructured covariance matrices, independent of each other and of the residual errors *ε_iet_*∼*N*(0, *σ*^2^). This structure accounts for repeated measurements within eyes and for the correlation between the two eyes of each patient. When the random-slope model could not be estimated, a model with random intercepts only was fitted. For MD, which was measured only in treated eyes, eye terms were omitted. The breakpoint was prespecified at 7 months rather than 6 to accommodate variation in the timing of the scheduled 6-month visit. For each eye we report the early slope (≤ 7 months), the late slope (> 7 months) and their difference, each with 95% confidence intervals.

To compare rates of change across modalities measured in different units, each model was refitted with Δ*_iet_* divided by the standard deviation of that outcome across all observations and both eyes, so that slopes are expressed in standard deviation (SD) units per month. Because this divides by a constant, the p-values are essentially identical to those of the native-unit models. Model assumptions were checked with Q-Q plots of normalized residuals.

Because signed change allows thickening from intraretinal fluid in some eyes to offset thinning in others, total retinal thickness was also analyzed as the magnitude of change from baseline, |Δ|, with treated and fellow eyes in one model and eye-by-period interaction terms. The fellow eye serves as the reference for the positive bias that measurement noise introduces into any magnitude measure (Supplementary Table S1).

To test whether early change predicts later vision loss, an early slope was calculated for each treated eye and outcome as the least-squares slope of change from baseline over visits at or before 7 months, constrained through baseline. Rates were expressed on the same scales as the models (percent per month for MBR, percentage points per month for superpixels and skeleton density, µm per month for OCT). Outcomes were change from baseline in treated-eye logMAR and MD at the visit closest to 24 months within an 18 to 36-month window. Two patients without a visit in that window (follow-up 6 and 12.5 months due to death from metastatic melanoma in one patient and follow up closer to home in the second patient) were excluded, leaving 11. Associations were tested with Spearman correlation, and, because one patient can strongly influence a correlation in a sample of 11, each correlation was recomputed with each patient omitted in turn (leave-one-out analysis). As sensitivity analyses, we repeated the correlations using fellow-eye-corrected slopes (treated minus fellow) and outcomes at the last visit (Supplementary Table S2). The prediction analysis was exploratory and not adjusted for multiple comparisons. Tests were two-sided with α = 0.05. Mixed models were fit in R 4.6.1 using the nlme package (version 3.1-169); the magnitude and prediction analyses were performed in Python (statsmodels 0.15, SciPy 1.17).

## RESULTS

### Participants

Mean age at enrollment was 57 years, 46% of patients were female, and 54% had hypertension (Table 1). Patients were followed for a mean of 33 months (median 38, range 6 to 51) with a mean of 7 imaging visits including baseline (range 3 to 11). Two patients had truncated follow-up (6 and 12.5 months). All patients were prescribed 85 Gy to the tumor apex, giving a mean dose of 57 Gy to the macula and 38 Gy to the optic nerve head (Supplementary Tables S3 and S4). All received bevacizumab at plaque removal, and 8 received additional injections during follow-up. By the end of follow-up period, 11 of 13 patients (85%) had radiation retinopathy on fundus photography, at a mean of 20.5 months after treatment. A representative treated eye is shown in Figure 1.

**Figure 1.**
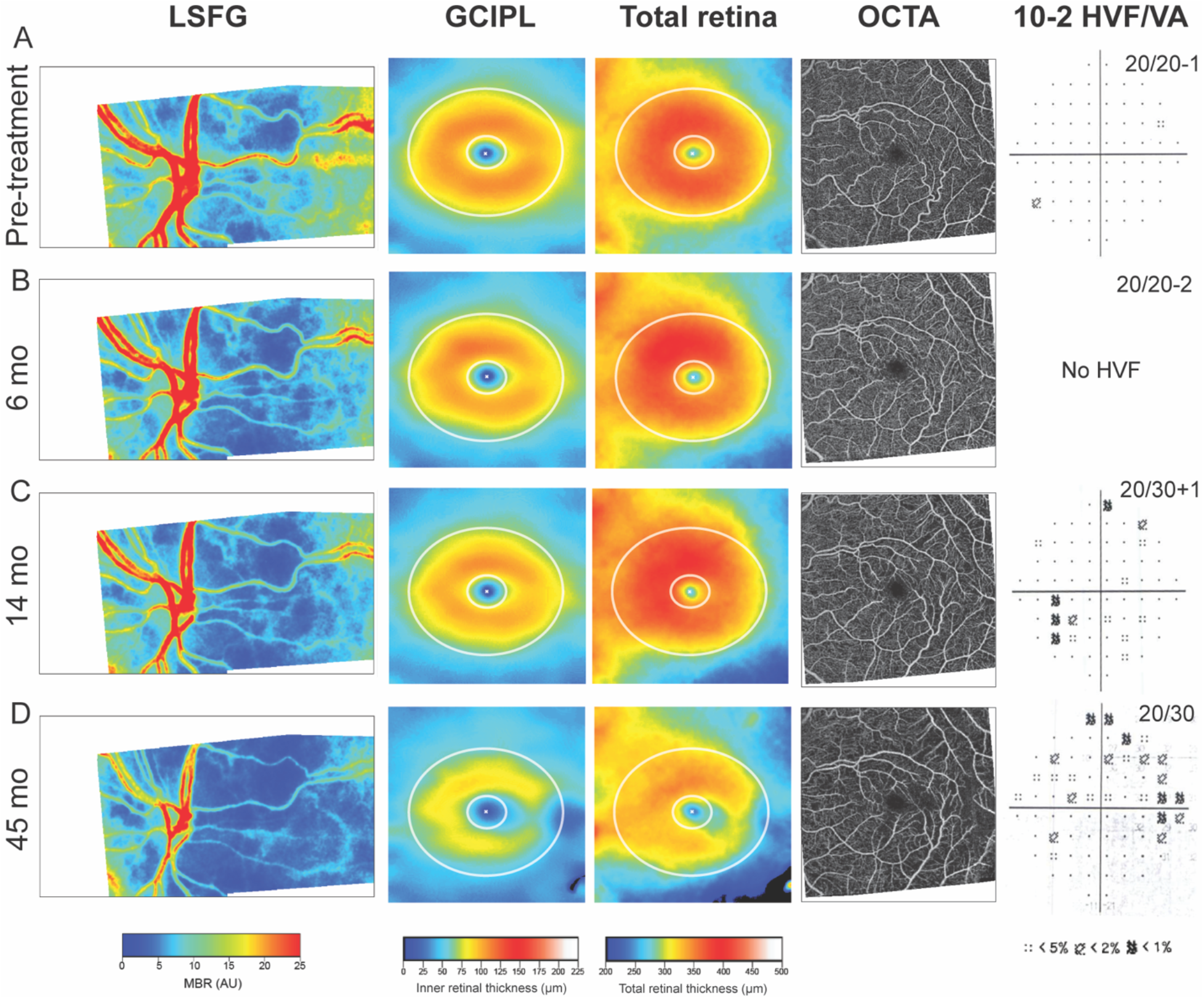
Imaging modalities to assess longitudinal response to radiation therapy. From left to right, representative LSFG, inner retinal OCT, total retinal OCT, inner retinal OCTA, 10-2 visual field mean deviation maps, and ETDRS visual acuity values are given for the irradiated eye of a patient imaged pre-radiotherapy (A) and at 6 (B), 14 (C), and 45 (D) months (mo) post-radiotherapy. LSFG and OCTA images were registered longitudinally to ensure the same area was compared over time; white space in those images represents areas omitted from the analysis. For OCT scans, an area between the two concentric ellipses centered on the fovea (white) was analyzed for consistency across time points.

### LSFG blood flow declined steeply in the first 7 months, then more slowly

In treated eyes, all five LSFG indices changed significantly in the early period (Table 2, Fig. 2). Expressed as percent change from baseline (Supplementary Table S5), whole-image MBR declined by 1.87% per month (95% CI 0.88 to 2.85; p < 0.001), P_90_ MBR by 1.83% per month (p < 0.001) and P_10_ MBR by 1.92% per month (p = 0.003), which over the 7-month early period corresponds to a loss of about 13% of baseline flow for each index (for example, 1.87% per month × 7 months = 13.1%). Because low-flow and high-flow area are themselves percentages of the image, their change is given in percentage points, that is, absolute change (Methods): low-flow area increased by 1.32 and high-flow area decreased by 0.40 percentage points per month (both p < 0.001). After 7 months, the decline in MBR slowed about three- to fourfold (Supplementary Table S5; whole-image MBR −0.49% per month, p = 0.005; P_10_ −0.66% per month, p < 0.001; P_90_ −0.42% per month, p = 0.054), and in native units the late slope differed significantly from the early slope for all five indices (p = 0.002 to 0.042; Table 2). Percent-change estimates and the alternative response scales are shown in Supplementary Table S5 and Supplementary Fig. S1.

**Figure 2.**
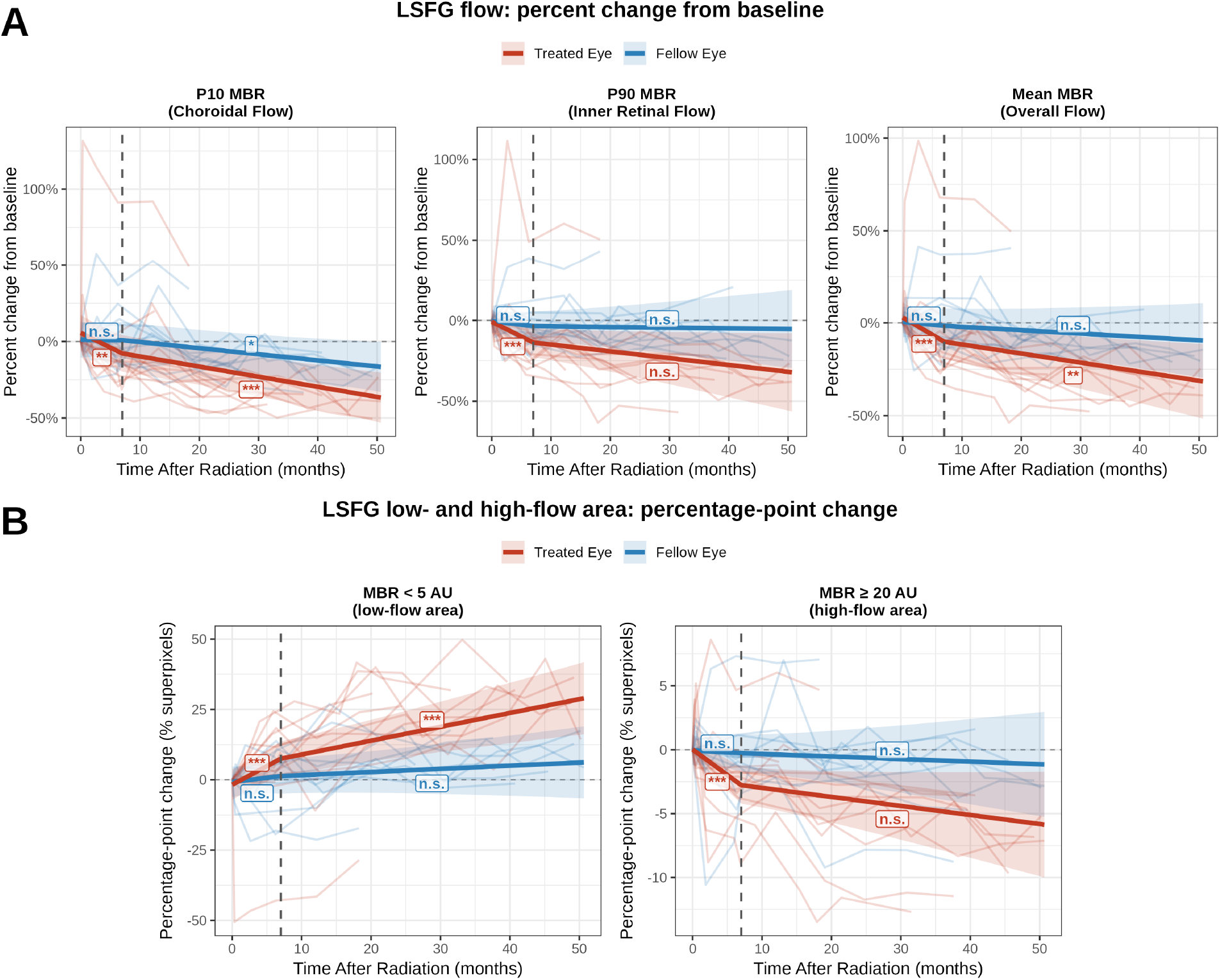
Change in LSFG blood flow after brachytherapy. (A) Percent change from baseline in P_10_ MBR (choroidal flow), P_90_ MBR (inner retinal flow) and whole-image MBR (labeled Mean MBR). (B) Percentage-point change in low-flow area (MBR < 5 AU; primarily choroidal blood flow, panel label 0-5% SuperPx) and high-flow area (MBR ≥ 20 AU; primarily inner retinal blood flow from arteriolar branches of the central retinal artery, panel label ≥20% SuperPx). An increase in low-flow area and a decrease in high-flow area both indicate reduced flow. Thin lines show individual eyes; thick lines and shaded bands show the population estimate and pointwise 95% CI for treated (red) and normal fellow (blue) eyes. The dashed vertical line marks the 7-month division between early and late periods. Labels give the significance of the slope in each period (n.s., not significant; one, two and three asterisks, p < 0.05, p < 0.01 and p < 0.001). Five global indices of LSFG blood flow were quantified: the percentage of superpixels in the image with low flow and high flow; the mean MBR of the lowest 10% (P_10_ MBR) and highest 10% (P_90_ MBR) flow value of superpixels; and the whole-image mean MBR. P_10_ MBR predominantly reflects tissue (choroidal) flow and P_90_ MBR predominantly reflects flow in the larger retinal vessels.

**Table 2.** Slopes of change from baseline in the early (≤ 7 months) and late (> 7 months) periods, in native units per month, from piecewise linear mixed-effects models.

| **Outcome<br>(units per month)** | **Eye** | **Early slope (95% CI)** | **p** | **Late slope (95% CI)** | **p** | **Late − early, p** |
|---|---|---|---|---|---|---|
| Low-flow area, MBR < 5 AU (pp) | F | 0.297 (−0.412, 1.006) | 0.412 | 0.112 (−0.115, 0.339) | 0.333 | 0.653 |
|  | T | **1.321 (0.615, 2.026)** | **<0.001** | **0.492 (0.264, 0.719)** | **<0.001** | **0.042** |
| High-flow area, MBR ≥ 20 AU (pp) | F | −0.030 (−0.226, 0.167) | 0.767 | −0.020 (−0.099, 0.059) | 0.616 | 0.932 |
|  | T | **−0.399 (−0.594, −0.203)** | **<0.001** | −0.071 (−0.150, 0.008) | 0.080 | **0.003** |
| P<sub>10</sub> MBR (AU) | F | −0.006 (−0.053, 0.041) | 0.801 | **−0.014 (−0.028, −0.001)** | **0.036** | 0.755 |
|  | T | **−0.094 (−0.141, −0.048)** | **<0.001** | **−0.027 (−0.041, −0.014)** | **<0.001** | **0.013** |
| P<sub>90</sub> MBR (AU) | F | −0.126 (−0.377, 0.124) | 0.323 | −0.003 (−0.122, 0.117) | 0.964 | 0.368 |
|  | T | **−0.512 (−0.762, −0.263)** | **<0.001** | −0.111 (−0.231, 0.009) | 0.069 | **0.003** |
| Whole-image MBR (AU) | F | −0.034 (−0.131, 0.062) | 0.487 | −0.016 (−0.054, 0.021) | 0.391 | 0.742 |
|  | T | **−0.218 (−0.314, −0.121)** | **<0.001** | **−0.051 (−0.088, −0.013)** | **0.008** | **0.002** |
| GC-IPL thickness (µm) | F | 0.008 (−0.296, 0.312) | 0.957 | −0.052 (−0.250, 0.146) | 0.608 | 0.696 |
|  | T | **−0.549 (−0.851, −0.248)** | **<0.001** | **−0.495 (−0.694, −0.295)** | **<0.001** | 0.723 |
| Total retinal thickness (µm) | F | 0.059 (−0.809, 0.927) | 0.895 | −0.093 (−0.474, 0.289) | 0.634 | 0.756 |
|  | T | **−1.416 (−2.276, −0.556)** | **0.001** | **−0.481 (−0.866, −0.096)** | **0.014** | 0.054 |
| OCTA skeleton density (pp) | F | −0.020 (−0.047, 0.006) | 0.135 | −0.002 (−0.013, 0.009) | 0.743 | 0.236 |
|  | T | −0.012 (−0.039, 0.015) | 0.374 | **−0.025 (−0.037, −0.014)** | **<0.001** | 0.394 |
| Visual acuity (logMAR) | F | −0.003 (−0.019, 0.013) | 0.720 | 0.002 (−0.010, 0.013) | 0.781 | 0.556 |
|  | T | 0.002 (−0.014, 0.019) | 0.786 | **0.020 (0.008, 0.032)** | **<0.001** | **0.025** |
| 10-2 mean deviation (dB) | T | −0.215 (−0.624, 0.194) | 0.303 | **−0.154 (−0.295, −0.014)** | **0.032** | 0.804 |

T, treated eye; F, fellow eye; pp, percentage points (absolute change in a quantity that is itself a percentage); AU, arbitrary units. Percent change from baseline for the MBR indices and OCT thickness, the scale used for these outcomes in the text, is given in Supplementary Table S5. Bold, p < 0.05. Five global indices of LSFG blood flow were quantified: the percentage of superpixels in the image with low flow (MBR < 5 AU; primarily choroidal blood flow) and high flow (MBR ≥ 20 AU; primarily inner retinal blood flow from arteriolar branches of the central retinal artery); the mean MBR of the lowest 10% (P<sub>10</sub> MBR) and highest 10% (P<sub>90</sub> MBR) flow value of superpixels; and the whole-image mean MBR. P<sub>10</sub> MBR predominantly reflects tissue (choroidal) flow and P<sub>90</sub> MBR predominantly reflects flow in the larger retinal vessels.

### Inner retinal thinning began early and progressed steadily

Treated-eye GC-IPL thickness declined significantly in both periods at a similar rate (early −0.55 µm per month, late −0.50 µm per month; both p < 0.001; difference p = 0.72), corresponding to about 0.7% and 0.6% of baseline per month, respectively (Table 2, Supplementary Table S5, Fig. 3). Total retinal thickness declined by 1.42 µm per month in the early period (p = 0.001) and by 0.48 µm per month in the late period (p = 0.014), although the difference between periods did not reach statistical significance (p = 0.054). Early thinning was most pronounced in two eyes in which the tumor extended toward the macula and the calculated dose to the superotemporal macula was highest. Signed change in total thickness underestimated structural change, because 21% of post-baseline treated-eye visits were thicker than baseline, consistent with intraretinal fluid, whereas only 5% of GC-IPL values were. When analyzed as magnitude of change relative to the fellow eye, total thickness changed significantly in both the early (+1.15 µm per month, p = 0.014) and late (+0.62 µm per month, p = 0.004) periods (Supplementary Table S1).

**Figure 3.**
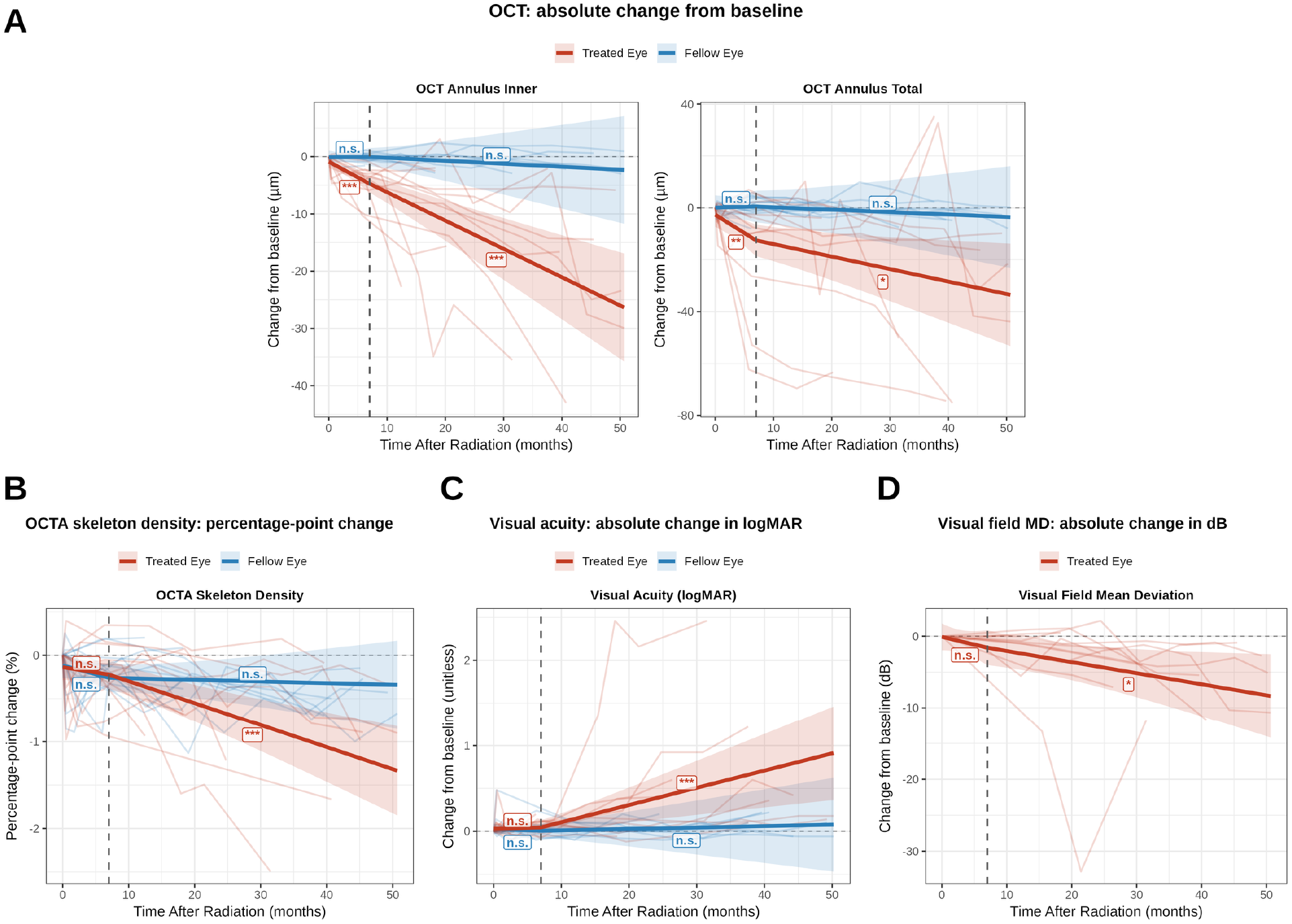
Change in retinal structure, microvasculature and visual function after brachytherapy. (A) GC-IPL (labeled Annulus Inner) and total retinal (labeled Annulus Total) thickness, change from baseline in µm. (B) OCTA skeleton density, percentage-point change. (C) Visual acuity, change in logMAR. (D) 10-2 mean deviation, change in dB, treated eye only. Conventions as in Figure 2.

### *Microvascular density and visual function changed* significantly *only after 7 months*

In treated eyes, OCTA skeleton density did not change significantly in the early period (−0.012 percentage points per month, p = 0.37) but declined in the late period (−0.025 percentage points per month, p < 0.001). Visual acuity did not change significantly in the early period (+0.002 logMAR per month, p = 0.79) and worsened in the late period (+0.020 logMAR per month, p < 0.001; difference p = 0.025), a rate equivalent to about one line per 5 months. For MD, only two patients had a follow-up field within the first 7 months, so the early slope was imprecise (−0.22 dB per month, 95% CI −0.62 to 0.19; p = 0.30) and could not be distinguished from the late slope (p = 0.80); MD decline reached significance only in the late period (−0.15 dB per month, p = 0.032) (Table 2, Fig. 3).

### Fellow eyes were largely stable

No outcome changed significantly in fellow eyes in the early period. In the late period, the only significant change was a small decline in P_10_ MBR (−0.40% per month, p = 0.011), compared with −0.66% per month in treated eyes (Supplementary Table S5).

### LSFG indices showed the largest early changes

On the standardized scale, the early-period slopes of the LSFG indices in the treated eyes (−0.076 to −0.100 SD per month for the MBR and high-flow indices, and +0.075 for low-flow area) were generally larger in magnitude than those of GC-IPL (−0.059) and total thickness (−0.069), while OCTA skeleton density, logMAR and MD did not change significantly (Table 3, Fig. 4). The pattern reversed after 7 months, when the largest standardized slopes were for OCTA skeleton density (−0.058), logMAR (+0.054) and GC-IPL (−0.053), whereas the LSFG slopes fell to about −0.02 SD per month. The ratio of early to late slope, which is the same on the native and standardized scales, was about 3.5 to 4.6 for the MBR indices, 3.0 for total thickness and 1.1 for GC-IPL.

**Figure 4.**
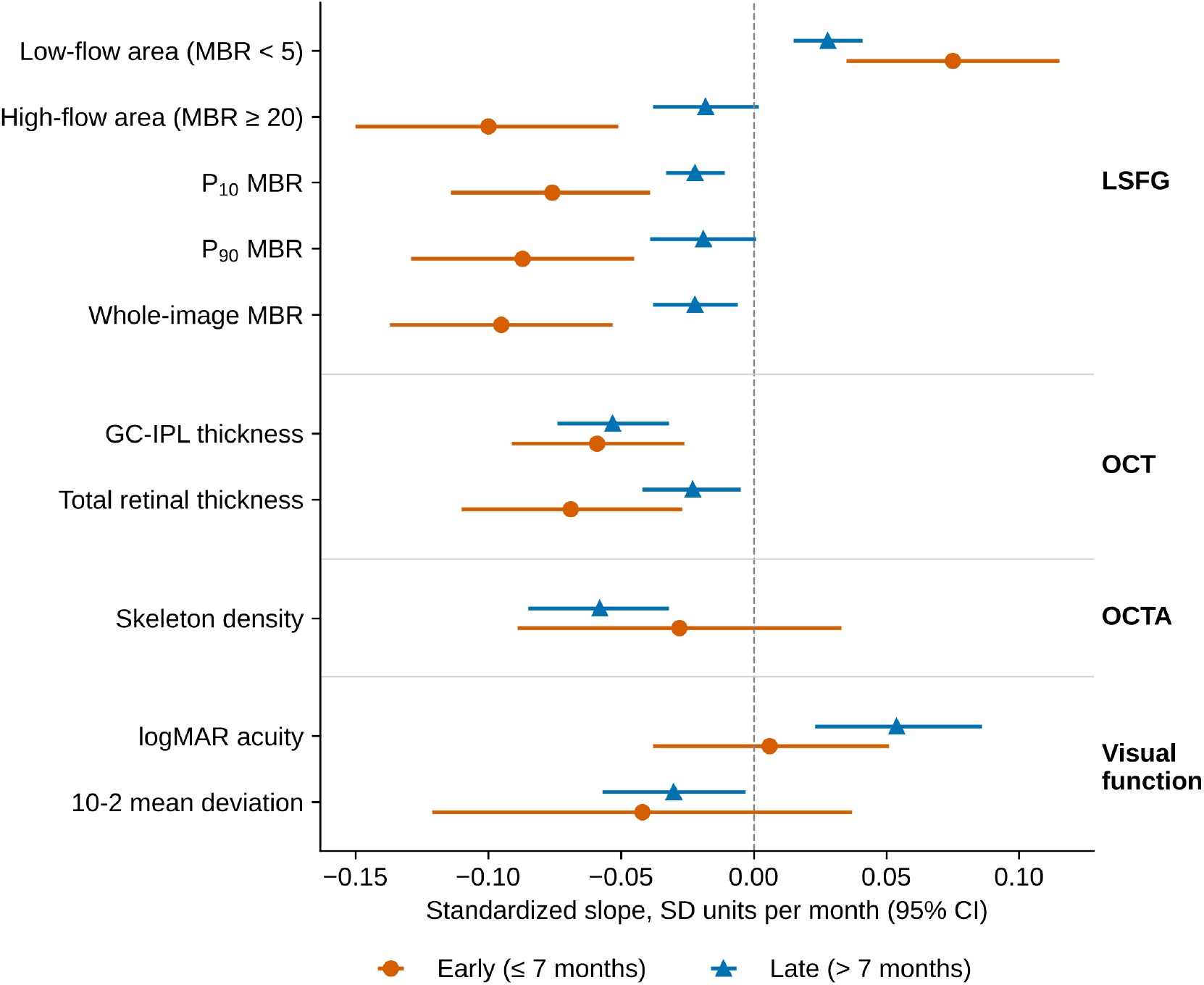
Standardized slopes of change in the treated eye, early (≤ 7 months, orange circles) and late (> 7 months, blue triangles), with 95% CI, in SD units per month. For low-flow area and logMAR, positive values indicate worsening; for all other outcomes, negative values indicate worsening.

**Table 3.**
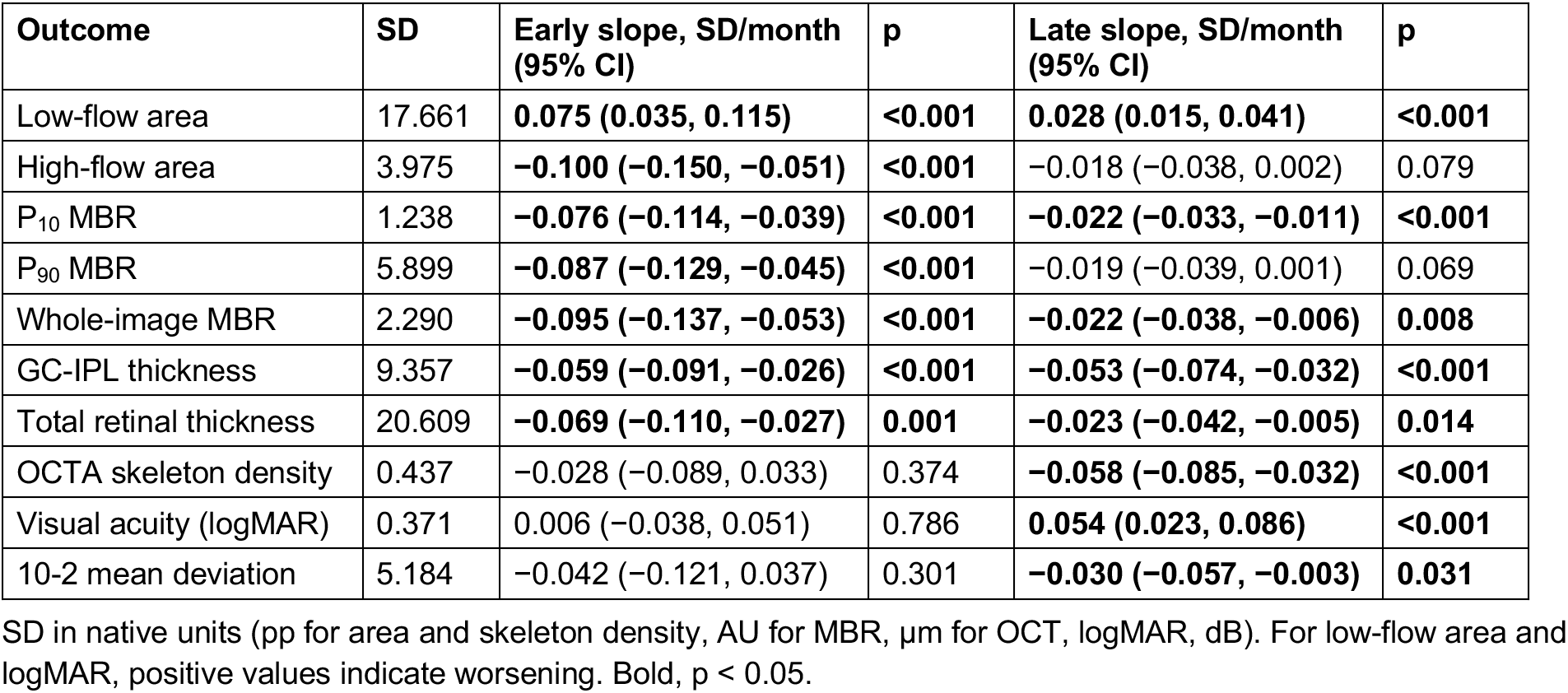
Standardized slopes in treated eyes. Change from baseline was divided by the SD of each outcome across all observations and both eyes.

| **Outcome** | **SD** | **Early slope, SD/month (95% CI)** | **p** | **Late slope, SD/month (95% CI)** | **p** |
|---|---|---|---|---|---|
| Low-flow area | 17.661 | **0.075 (0.035, 0.115)** | **<0.001** | **0.028 (0.015, 0.041)** | **<0.001** |
| High-flow area | 3.975 | **−0.100 (−0.150, −0.051)** | **<0.001** | −0.018 (−0.038, 0.002) | 0.079 |
| P<sub>10</sub> MBR | 1.238 | **−0.076 (−0.114, −0.039)** | **<0.001** | **−0.022 (−0.033, −0.011)** | **<0.001** |
| P<sub>90</sub> MBR | 5.899 | **−0.087 (−0.129, −0.045)** | **<0.001** | −0.019 (−0.039, 0.001) | 0.069 |
| Whole-image MBR | 2.290 | **−0.095 (−0.137, −0.053)** | **<0.001** | **−0.022 (−0.038, −0.006)** | **0.008** |
| GC-IPL thickness | 9.357 | **−0.059 (−0.091, −0.026)** | **<0.001** | **−0.053 (−0.074, −0.032)** | **<0.001** |
| Total retinal thickness | 20.609 | **−0.069 (−0.110, −0.027)** | **0.001** | **−0.023 (−0.042, −0.005)** | **0.014** |
| OCTA skeleton density | 0.437 | −0.028 (−0.089, 0.033) | 0.374 | **−0.058 (−0.085, −0.032)** | **<0.001** |
| Visual acuity (logMAR) | 0.371 | 0.006 (−0.038, 0.051) | 0.786 | **0.054 (0.023, 0.086)** | **<0.001** |
| 10-2 mean deviation | 5.184 | −0.042 (−0.121, 0.037) | 0.301 | **−0.030 (−0.057, −0.003)** | **0.031** |

SD in native units (pp for area and skeleton density, AU for MBR, µm for OCT, logMAR, dB). For low-flow area and logMAR, positive values indicate worsening. Bold, p < 0.05.

Normalized residuals were approximately normal for the five LSFG indices and OCTA skeleton density, whereas GC-IPL, total thickness, logMAR and MD departed from a normal distribution because of a small number of eyes with severe progression (Supplementary Fig. S2). Individual trajectories in native and standardized units are shown in Supplementary Fig. S3.

### Early decline in LSFG flow was associated with later vision loss

Among the 11 patients with a 24-month outcome, a steeper early decline in treated-eye P_90_ MBR was associated with greater worsening of logMAR at 24 months (*ρ* = −0.66, p = 0.028), as was a steeper decline in whole-image MBR (*ρ* = −0.61, p = 0.045) (Table 4, Fig. 5). High-flow area showed a similar but nonsignificant association (*ρ* = −0.56, p = 0.075). For MD, associations were in the same direction but did not reach significance with the primary predictor (whole-image MBR *ρ* = 0.59, p = 0.056; P_90_ *ρ* = 0.55, p = 0.083). No OCT or OCTA early slope was associated with either outcome (all |*ρ*| ≤ 0.39, p ≥ 0.23), including total thickness analyzed as signed change or as magnitude.

**Figure 5.**
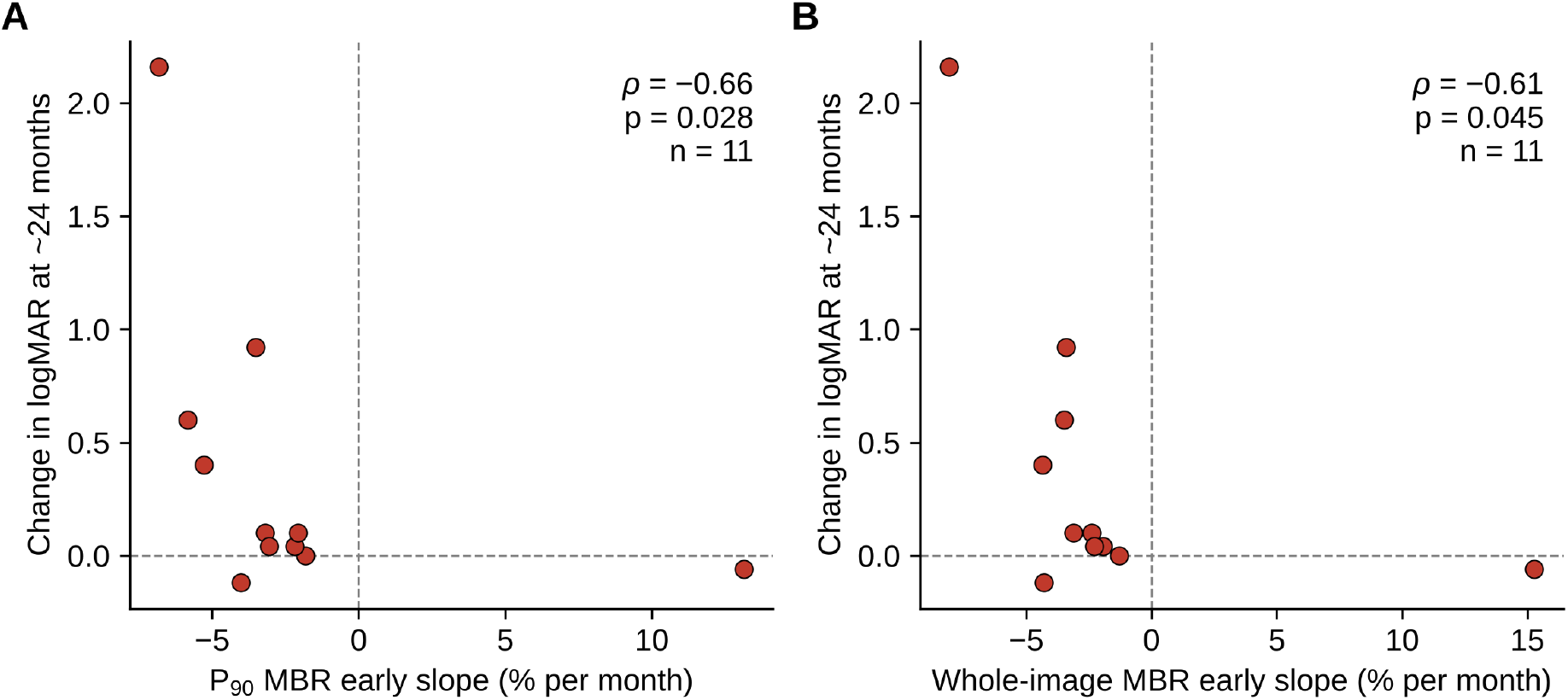
Early treated-eye slope (0 to 7 months) of P_90_ MBR (A) and whole-image MBR (B) versus change in logMAR at the visit closest to 24 months (n = 11). Each point is one patient. *ρ*, Spearman correlation coefficient.

**Table 4.**
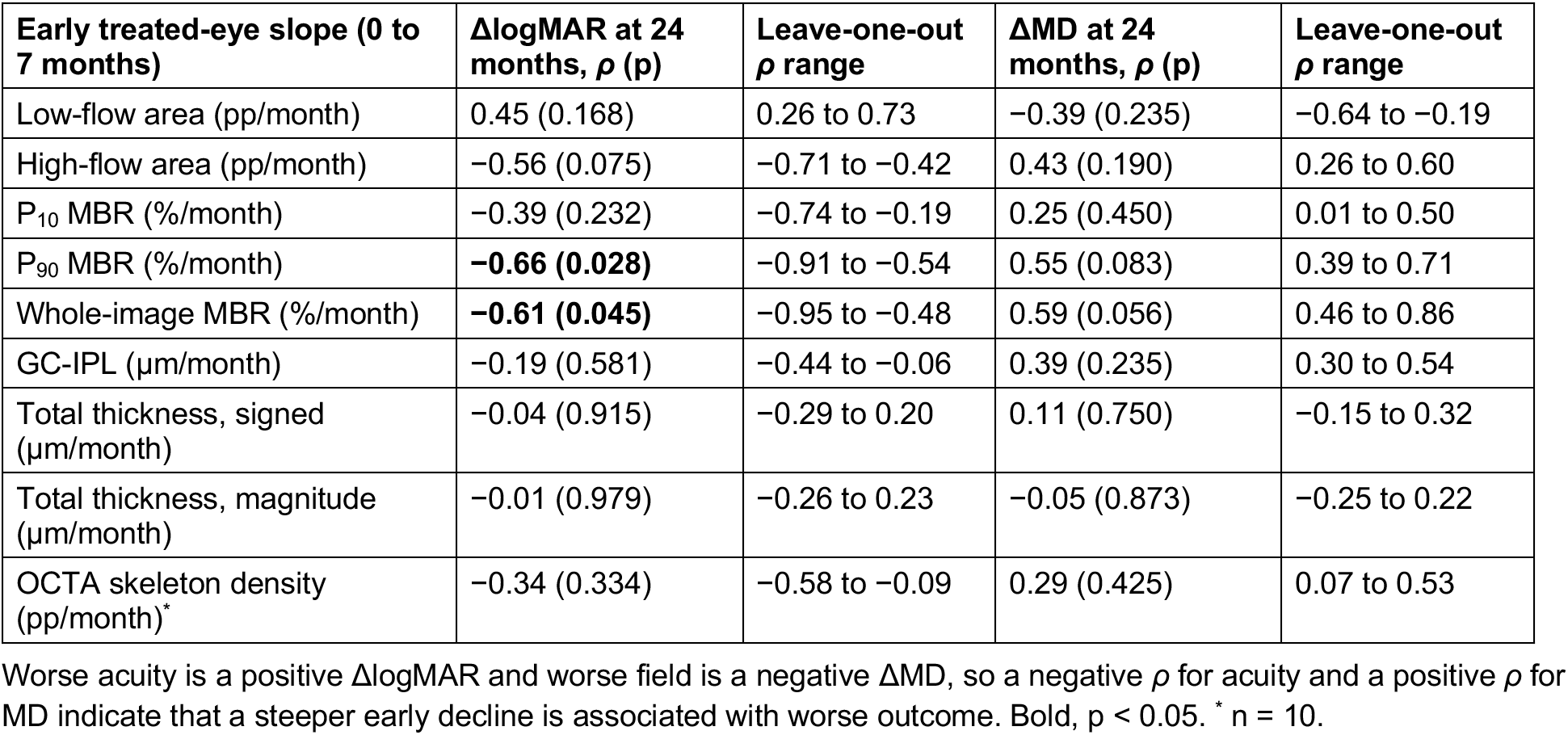
Spearman correlation between early treated-eye slopes and change in treated-eye visual acuity and 10-2 mean deviation at the visit closest to 24 months (n = 11).

The LSFG associations were consistent across sensitivity analyses (Supplementary Table S2). With fellow-eye-corrected slopes, whole-image MBR was associated with both logMAR (*ρ* = −0.68, p = 0.021) and MD at 24 months (*ρ* = 0.74, p = 0.010), and P_90_ with logMAR (*ρ* = −0.63, p = 0.038). With outcomes at the last visit, P_90_ remained associated with logMAR (*ρ* = −0.65, p = 0.032). With each patient omitted in turn, the correlation with logMAR remained between −0.54 and −0.91 for P_90_ MBR and between −0.48 and −0.95 for whole-image MBR, so the direction and approximate size of each association did not depend on any one patient. This included the patient whose flow increased markedly in the early period while acuity remained stable (rightmost point in Fig. 5); because Spearman correlation is based on ranks, the magnitude of that increase does not disproportionately affect *ρ*. With 10 patients, however, |*ρ*| must exceed about 0.63 for p < 0.05, and several leave-one-out correlations fell short of that (Table 4), so these associations should be regarded as preliminary.

## DISCUSSION

In this prospective study of both eyes of 13 patients followed from before brachytherapy, the global measures separated into three temporal patterns. Blood flow measured by LSFG fell steeply during the first 7 months and then declined more slowly. Inner retinal (GC-IPL) thinning began within the same early period but progressed at a similar rate throughout follow-up. OCTA skeleton density, visual acuity and visual field MD did not change significantly until after 7 months. On a common standardized scale, early flow decline was the largest change of any measure, and the rate of early flow decline, but not of structural or microvascular change, was associated with acuity loss 2 years after treatment.

The biphasic pattern of flow loss is consistent with early vascular injury. Irradiated microvascular beds lose perfusion within hours to days in animal models,^18–20^ and endothelial injury, through endothelial swelling that narrows the capillary lumen^42^ as well as loss of vasodilator capacity and vasoconstriction, is a plausible basis for an acute fall in flow that precedes capillary closure. In a mouse model of radiation retinopathy, perivascular leakage at 10 days preceded vascular and neuronal loss, but LSFG, which in pigmented mice records flow mainly in the larger retinal arterioles rather than in capillaries or choroid, did not detect a change in flow;^43^ the difference from our patients may reflect this limitation as well as differences between species. Proton irradiation of the mouse eye likewise caused pericyte loss, gliosis and microglial activation, and reduced photoreceptor responses on electroretinography by 24 weeks, without visible change on fundus imaging.^44^ The decline in P_10_ MBR, which predominantly reflects choroidal tissue flow, shows that the choroid is involved from the start, which is relevant to the outer retina it supplies. Reduced choriocapillaris flow has also been reported years after proton beam therapy.^45^ The slower late decline, together with the absence of a significant early change in OCTA skeleton density, suggests that the early flow reduction is not simply the result of capillary loss visible on OCTA but may precede it. The associations of early flow decline with later acuity and field loss are in keeping with findings after cranial irradiation, in which early hypoperfusion and blood-brain barrier disruption predict late cognitive decline.^46,47^

This analysis also shows that flow is not the only measure that changes early. GC-IPL thinned significantly within 7 months, and at a similar rate thereafter, indicating that neuronal loss in the macula can begin soon after treatment rather than only after clinically apparent retinopathy. Early thinning was concentrated in eyes with tumors close to the macula and the highest regional macular dose, suggesting direct injury, and in some eyes retrograde loss from optic nerve head involvement may contribute. Early change in total thickness is harder to interpret, because it combines neuronal thinning, radiation-induced intraretinal fluid, and possibly resolution of tumor-associated subretinal fluid present at baseline. The magnitude analysis shows that fluid offsets thinning in signed averages and masks ongoing structural change after 7 months. Unlike early flow change, early OCT change did not predict later vision loss, which suggests that the extent of early neuronal thinning in this central annulus is less informative about eventual outcome than the vascular response, although the sample is small.

The absence of a significant early change in OCTA skeleton density should not be read as absence of early microvascular injury. Radiation capillary dropout begins as small clusters of nonperfused capillaries in the terminal bed between arteriolar and venular branches, which later coalesce.^10–12^ A single density value for a 6 × 6 mm scan averages these focal lesions with the large area of normal capillaries, and is further affected by signal strength and by capillaries that carry plasma but not red cells during acquisition. The global index therefore becomes abnormal only when dropout is extensive. Other cohorts have detected subclinical capillary loss, with reduced parafoveal density in eyes without clinical maculopathy^13^ and reduced vessel skeleton density by 6 months after treatment, including in eyes without visible retinopathy.^14^ Both studies analyzed the central 3 × 3 mm, one with the same instrument we used,^13^ whereas our index averaged a 6 × 6 mm scan, which dilutes focal parafoveal loss. Visual acuity and MD are similarly insensitive to focal change until it involves the fovea or a sufficient area of the central field.

Fellow eyes were stable, with one exception: a small late decline in P_10_ MBR, about 60% of the late rate in treated eyes (Supplementary Table S5). This could reflect age-related or systemic vascular change over 3 years, a remote effect of radiation, or measurement drift, and our data cannot distinguish these. Its absence in the early period and in every other fellow-eye measure indicates that the early treated-eye changes are attributable to radiation.

All patients received bevacizumab at plaque removal. Anti-VEGF agents can transiently reduce retinal blood flow measured by LSFG, with recovery within weeks.^48–50^ Some early visits fell within this window (Supplementary Fig. S4) and may have contributed to early flow reduction. However, flow continued to decline across the 7-month early period, beyond the expected duration of an injection effect, and the fellow eye, which was not injected, provides a reference. Whether the timing and frequency of anti-VEGF treatment modify flow loss and outcome deserves study in a larger cohort.^51^

Our findings have practical implications. The first months after brachytherapy are when flow changes most, which identifies this period as the window in which to measure a vascular response and to test protective treatments. Anti-VEGF treatment has moved progressively earlier, to high-risk eyes before clinical signs appear,^52^ which makes an early marker of risk more valuable. Prophylactic intravitreal bevacizumab after plaque brachytherapy reduced clinically evident maculopathy and improved median acuity at 4 years in a large nonrandomized comparison, although the proportion of eyes with acuity of 20/200 or worse did not differ,^53^ and a trial comparing intravitreal faricimab or a fluocinolone implant with observation is under way.^54^ Early flow decline could serve to stratify risk and as an early endpoint in such trials, with structural and functional outcomes measured later.

The main limitation of this report is intrinsic to global indices. Radiation injury in this cohort was typically focal or regional at onset, determined by tumor location and the steep dose gradient from the treatment plaque, and a single value per scan averages injured and uninjured retina. Global indices also cannot separate opposing processes in the same region, such as fluid and neuronal loss, or determine which tissue is affected first in an individual eye. A similar progression occurs in glaucoma, where analysis of change moved from rates of change in global indices such as MD^55^ to pointwise^56^ and event-based^57^ field analysis, and to focal analysis of macular ganglion cell loss,^58^ which can reveal progression that standard field-based analyses miss.^59^ Further analyses of this cohort along those lines are under way, using clinical imaging that extends beyond the study period to date the first change in each modality, relating regional layer thickness and 10-2 field sectors to regional radiation dose, and analyzing the individual retinal capillary plexuses and the choriocapillaris by OCTA.

Other limitations include the small sample, which reflects recruitment and follow-up constraints during the COVID-19 pandemic, limits power for the prediction analysis, and makes the results sensitive to individual patients, as the leave-one-out analysis shows. The prediction analysis involved multiple comparisons and should be considered exploratory. The 7-month early vs late division was chosen before analysis on the basis of the visit schedule and was not optimized, and with more frequent early visits the initial decline in flow might prove steeper, and closer to exponential than linear. Visual fields were obtained less often than imaging, with only two patients tested in the first 7 months, and some patients had only one study visit in that period because their more frequent early follow-up took place closer to home. The LSFG field is centered on the optic nerve head and adjacent retina and does not coincide with the macular OCT and OCTA scans. Finally, a few eyes with severe progression caused the model residuals for OCT, acuity and MD to depart from a normal distribution (Supplementary Fig. S2), so confidence intervals for these outcomes should be interpreted with caution.

In conclusion, after ^125^I-plaque brachytherapy, global LSFG blood flow indices decline steeply over the first 7 months, the largest early change of any measure on a standardized scale, while inner retinal thinning progresses steadily from early on and microvascular dropout and vision loss become measurable only later. The rate of early flow decline is associated with vision loss at 2 years. These findings define an early vascular window after treatment and motivate regional analysis of the same data to identify where and in which tissue radiation injury begins.

## Data Availability

All data produced in the present study are available upon reasonable request.

## ACKNOWLEDGMENTS

The authors thank Bradley T. Loeffler, MS, for preliminary statistical analysis and statistical modeling, and Julie Ellis Strand, RN, for assistance with patient testing.

Use of generative artificial intelligence: Claude (Anthropic; model Claude Opus 5.5, accessed through claude.ai between September and November 2026) was used to assist with grammatical revision of the manuscript text. The authors reviewed and verified all analyses, text and references and take full responsibility for the content.

## Commercial relationships disclosures

None.

## SUPPLEMENTARY MATERIAL

**Supplementary Figure S1.**
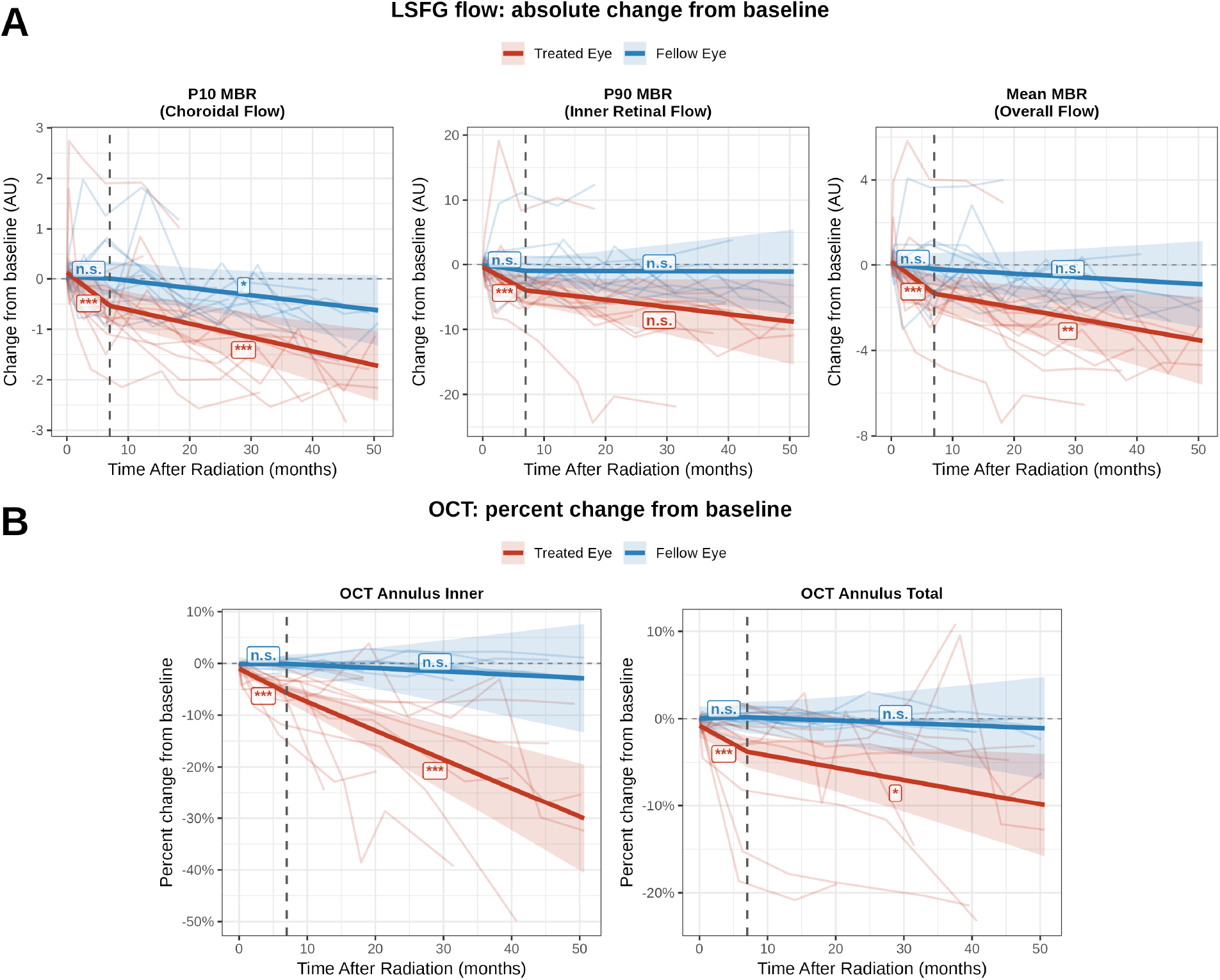
(A) LSFG MBR indices as absolute change from baseline (AU). (B) OCT thickness as percent change from baseline. Conventions as in Figure 2.

**Supplementary Figure S2.**
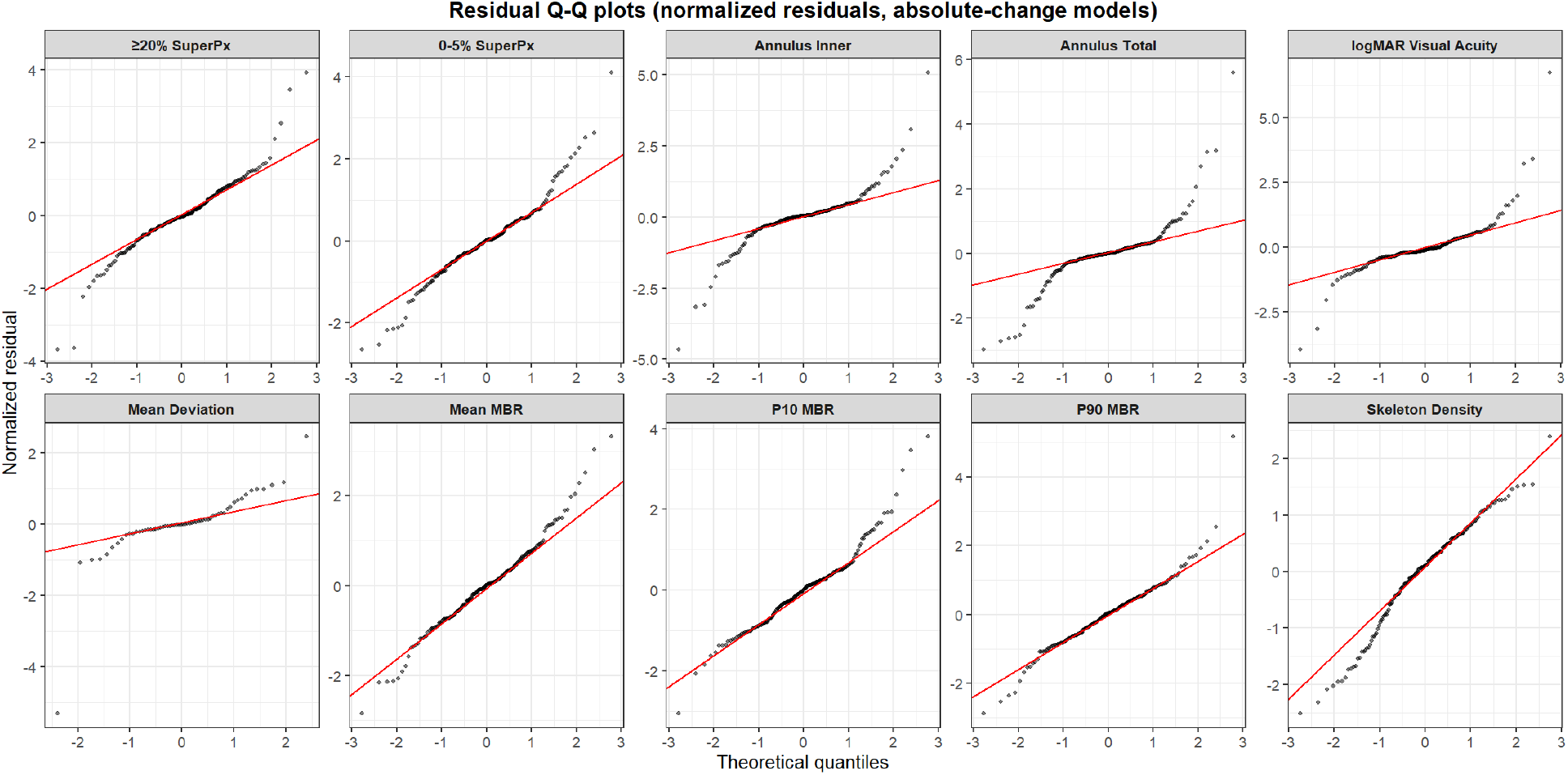
Q-Q plots of normalized residuals from the native-unit models. Points on the red line indicate normally distributed residuals.

**Supplementary Figure S3.**
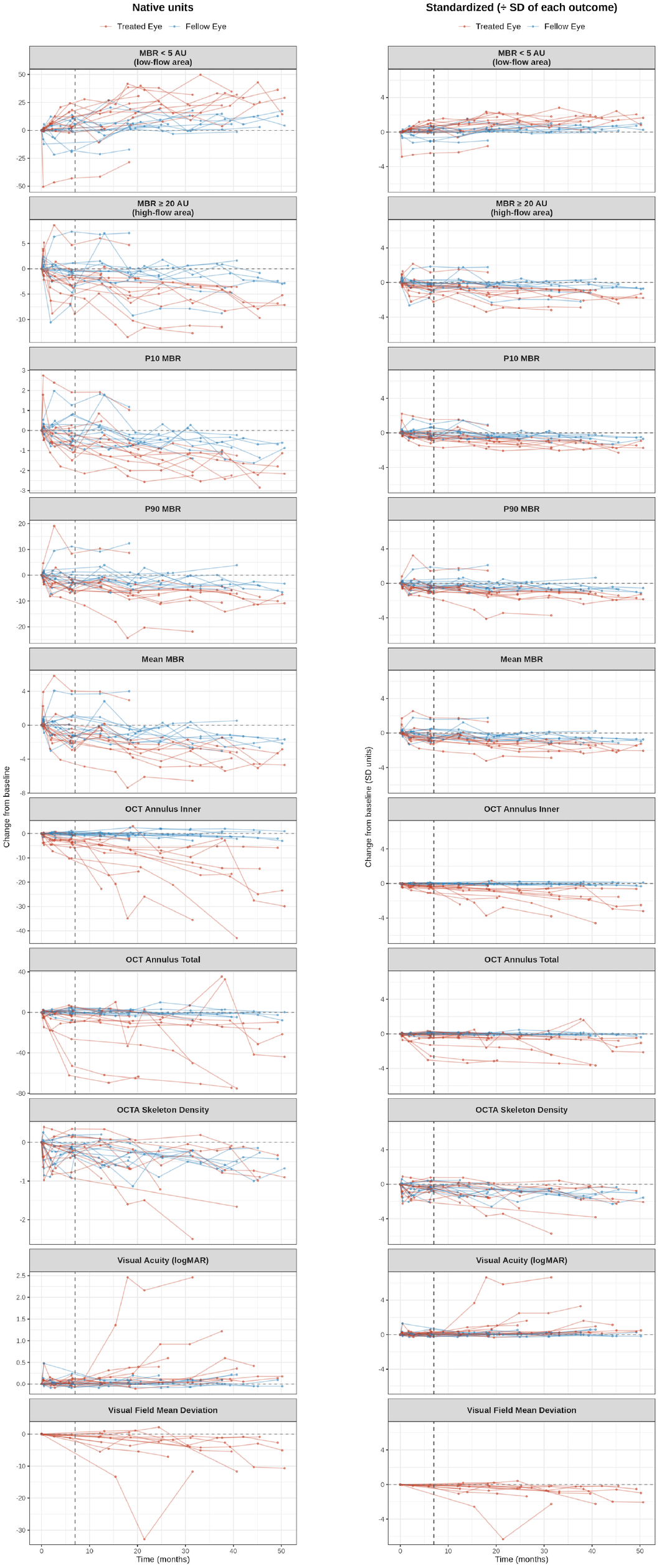
Individual trajectories of change from baseline in native units (left) and divided by the SD of each outcome (right), for treated (red) and fellow (blue) eyes. Annulus Inner, GC-IPL thickness; Mean MBR, whole-image MBR.

**Supplementary Figure S4.**
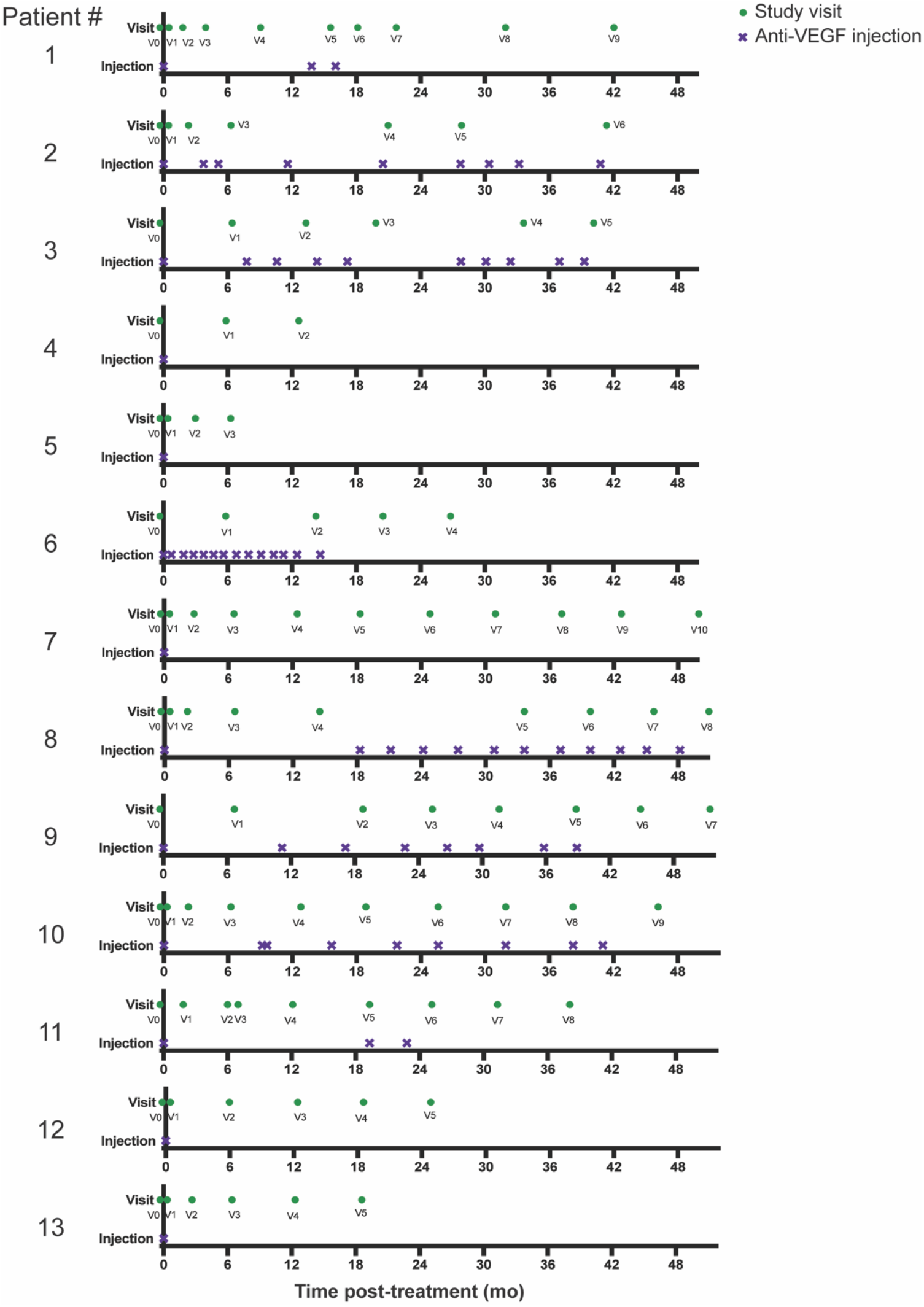
Schedule of study visits and anti-VEGF injections for each patient. Circles mark study visits, beginning with the pre-treatment baseline at time 0; crosses mark anti-VEGF injections.

**Supplementary Table S1.** Total retinal thickness analyzed as signed change and as magnitude of change from baseline.

| **Model** | **Eye or contrast** | **Early slope, µm/month (95% CI)** | **p** | **Late slope, µm/month (95% CI)** | **p** |
|---|---|---|---|---|---|
| Signed change | Treated − fellow | **−1.46 (−2.70, −0.22)** | **0.021** | −0.38 (−0.99, 0.22) | 0.214 |
| Magnitude of change | Treated | **1.41 (0.51, 2.30)** | **0.002** | **0.65 (0.23, 1.08)** | **0.003** |
|  | Fellow | **0.24 (0.07, 0.41)** | **0.005** | 0.00 (−0.05, 0.06) | 0.895 |
|  | Treated − fellow | **1.15 (0.24, 2.06)** | **0.014** | **0.62 (0.20, 1.04)** | **0.004** |

Magnitude of change is \|Y<sub>t</sub> − Y<sub>0</sub>\| per eye, so thickening and thinning both count as change. Because measurement noise biases any magnitude measure upward, the fellow eye is the appropriate reference. Models with patient-eye random intercept and slope. Bold, p < 0.05.

**Supplementary Table S2.** Sensitivity analyses of the prediction results: Spearman *ρ* (p), n = 11.

| **Early slope** | **ΔlogMAR 24 mo, fellow-corrected slope** | **ΔlogMAR last visit, treated slope** | **ΔMD 24 mo, fellow-corrected slope** | **ΔMD last visit, treated slope** |
|---|---|---|---|---|
| Low-flow area | 0.27 (0.415) | 0.44 (0.180) | −0.27 (0.417) | −0.39 (0.235) |
| High-flow area | −0.50 (0.119) | −0.55 (0.077) | 0.25 (0.450) | 0.23 (0.502) |
| P<sub>10</sub> MBR | −0.18 (0.600) | −0.31 (0.355) | 0.12 (0.729) | 0.17 (0.612) |
| P<sub>90</sub> MBR | **−0.63 (0.038)** | **−0.65 (0.032)** | 0.54 (0.089) | 0.38 (0.247) |
| Whole-image MBR | **−0.68 (0.021)** | −0.56 (0.071) | **0.74 (0.010)** | 0.35 (0.285) |
| GC-IPL | −0.16 (0.639) | −0.29 (0.385) | 0.42 (0.201) | 0.35 (0.285) |
| Total thickness, signed | 0.00 (0.989) | −0.26 (0.433) | 0.08 (0.811) | 0.52 (0.102) |
| Total thickness, magnitude | 0.14 (0.688) | 0.15 (0.650) | −0.22 (0.519) | −0.39 (0.235) |
| OCTA skeleton density<sup>*</sup> | 0.02 (0.947) | −0.50 (0.138) | −0.13 (0.726) | 0.26 (0.467) |

Fellow-corrected slope is the treated-eye early slope minus the fellow-eye early slope. Last visit is the final visit at or after 18 months (18 to 51 months). Bold, p < 0.05. <sup>\*</sup> n = 10.

**Supplementary Table S3.** Pre-treatment tumor features.

| **Feature** | **Value and (%)** |
|---|---|
| Involved uveal tissue, n (%) |  |
| Choroid<sup>*</sup> | 12 (92) |
| Ciliochoroidal<sup>†</sup> | 1 (8) |
| Tumor location relative to the optic disc, n (%) |  |
| Superior | 0 (0) |
| Superotemporal | 4 (31) |
| Superonasal | 2 (15) |
| Temporal | 1 (8) |
| Inferior | 1 (8) |
| Inferotemporal | 0 (0) |
| Inferonasal | 1 (8) |
| Nasal | 0 (0) |
| Peripheral macula | 2 (15) |
| Juxtapapillary | 2 (15) |
| Largest basal diameter, mm, mean (SD) [range] | 10.3 (3.3) [4.3 to 16.5] |
| Thickness, mm, mean (SD) [range] | 2.8 (2.1) [1.1 to 8.5] |
| Distance to optic disc, mm, mean (SD) [range] | 4.0 (2.7) [0.0 to 10.0] |
| Distance to foveola, mm, mean (SD) [range] | 4.2 (2.9) [0.2 to 10.0] |

<sup>\*</sup> Choroidal melanoma not involving the ciliary body or peripapillary region. <sup>†</sup> Choroidal melanoma involving the ciliary body.

**Supplementary Table S4.** Radiotherapy and adjuvant treatment.

| **Feature** | **Value** |
|---|---|
| Plaque shape, n (%) |  |
| Round | 10 (77) |
| Notched | 3 (23) |
| Plaque size, mm, mean (SD) [range] | 17 (2) [14 to 20] |
| Plaque insertion time, h, mean (SD) [range] | 104.3 (20.4) [68.7 to 141.0] |
| Radiation dose, Gy, mean (SD) [range] |  |
| Prescription dose<sup>*</sup> | 85.0 (0) |
| Tumor apex<sup>†</sup> | 103.6 (10.5) [79.4 to 119.1] |
| Optic disc<sup>‡</sup> | 41.8 (14.0) [25.9 to 71.1] |
| Foveola<sup>§</sup> | 57.1 (33.7) [13.5 to 117.3] |
| Imaged macula<sup>‖</sup> | 56.8 (34.6) [12.0 to 110.5] |
| Imaged optic nerve head<sup>#</sup> | 38.4 (14.3) [18.4 to 69.2] |
| Prophylactic bevacizumab |  |
| Injection at plaque removal, n (%) | 13 (100) |
| Additional injections during follow-up, n (%) | 8 (62) |
| Number of injections, mean (SD) [range] | 5 (5) [2 to 13] |
| Radiation retinopathy |  |
| Clinical diagnosis by end of follow-up, n (%) | 11 (85) |
| Time to diagnosis, months, mean (SD) [range] | 20.5 (12.3) [5.9 to 49.9] |

<sup>\*</sup> Dose prescribed to the base of the tumor. <sup>†</sup> Dose at a point 1 mm past the prescription point, calculated for treatment planning. <sup>‡</sup> Dose at the center of the optic disc, calculated for treatment planning. <sup>§</sup> Dose at the center of the fovea, calculated for treatment planning. <sup>‖</sup> Dose to the imaged 6 × 6 mm area of macula, custom dosimetry. <sup>#</sup> Dose to the imaged 4.5 × 4.5 mm area of optic nerve head, custom dosimetry.

**Supplementary Table S5.**
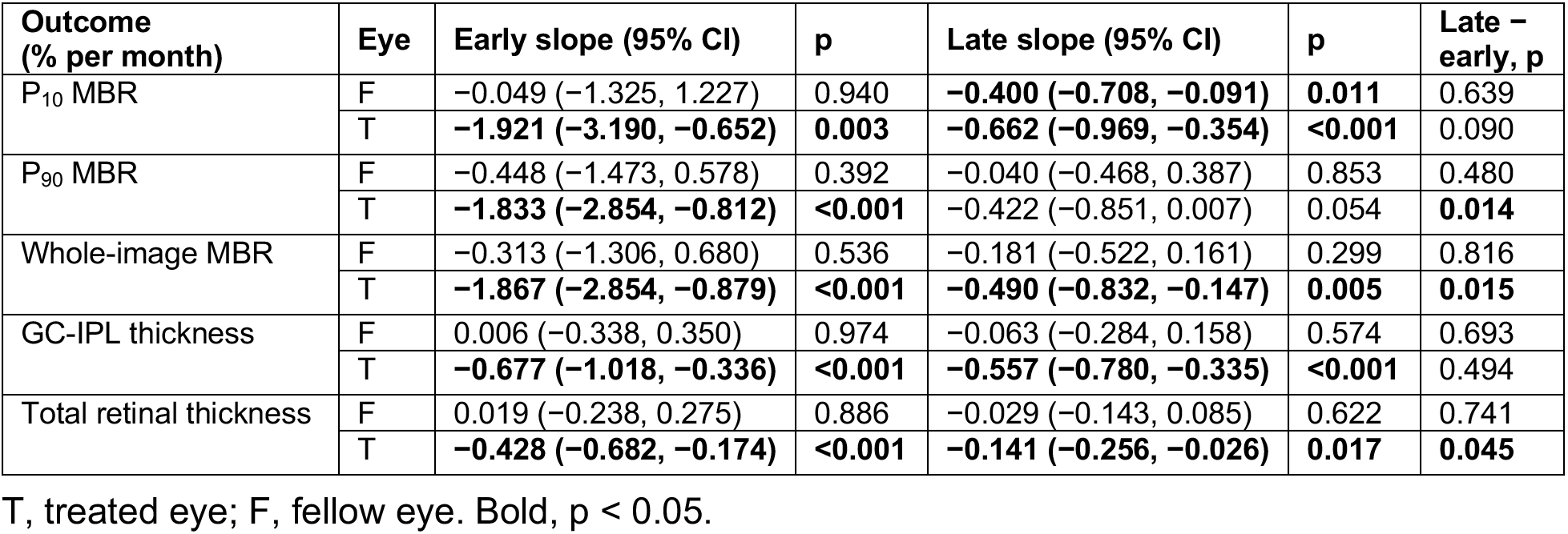
Slopes of percent change from baseline for MBR and OCT thickness.

| **Outcome<br>(% per month)** | **Eye** | **Early slope (95% CI)** | **p** | **Late slope (95% CI)** | **p** | **Late − early, p** |
|---|---|---|---|---|---|---|
| P<sub>10</sub> MBR | F | −0.049 (−1.325, 1.227) | 0.940 | **−0.400 (−0.708, −0.091)** | **0.011** | 0.639 |
|  | T | **−1.921 (−3.190, −0.652)** | **0.003** | **−0.662 (−0.969, −0.354)** | **<0.001** | 0.090 |
| P<sub>90</sub> MBR | F | −0.448 (−1.473, 0.578) | 0.392 | −0.040 (−0.468, 0.387) | 0.853 | 0.480 |
|  | T | **−1.833 (−2.854, −0.812)** | **<0.001** | −0.422 (−0.851, 0.007) | 0.054 | **0.014** |
| Whole-image MBR | F | −0.313 (−1.306, 0.680) | 0.536 | −0.181 (−0.522, 0.161) | 0.299 | 0.816 |
|  | T | **−1.867 (−2.854, −0.879)** | **<0.001** | **−0.490 (−0.832, −0.147)** | **0.005** | **0.015** |
| GC-IPL thickness | F | 0.006 (−0.338, 0.350) | 0.974 | −0.063 (−0.284, 0.158) | 0.574 | 0.693 |
|  | T | **−0.677 (−1.018, −0.336)** | **<0.001** | **−0.557 (−0.780, −0.335)** | **<0.001** | 0.494 |
| Total retinal thickness | F | 0.019 (−0.238, 0.275) | 0.886 | −0.029 (−0.143, 0.085) | 0.622 | 0.741 |
|  | T | **−0.428 (−0.682, −0.174)** | **<0.001** | **−0.141 (−0.256, −0.026)** | **0.017** | **0.045** |

T, treated eye; F, fellow eye. Bold, p < 0.05.

